# Awareness and knowledge of transgingival antimicrobial photodynamic therapy among dental postgraduates and interns in Chennai, India: a cross-sectional survey

**DOI:** 10.64898/2026.11.28.26369172

**Authors:** S Neena, C.M. Anitha, A Jovita, K Kaushik, A L Green Damian

**Affiliations:** Bachelor of Dental Surgery, Department of Periodontics, SRM Dental College, Bharathi Salai, Ramapuram, Chennai 600089, Tamil Nadu, India; Master of Dental Surgery, Senior Lecturer, Department of Periodontics, SRM Dental College, Bharathi Salai, Ramapuram, Chennai 600089, Tamil Nadu, India

**Keywords:** Photochemotherapy, Periodontitis, Lasers, Semiconductor, Dental education, Health knowledge

## Abstract

**Purpose:** To assess awareness and knowledge of transgingival antimicrobial photodynamic therapy (T-aPDT) among dental postgraduates and Compulsory Rotatory Residential Interns (CRRIs) in Chennai, India, and to compare the two groups.

**Methods:** A cross-sectional survey was conducted between July and October 2025 using a pretested, self-administered online questionnaire. Respondents aware of T-aPDT answered 15 knowledge items, scored 0–15, and two perception items. Groups were compared using the chi-square test, Fisher’s exact test, and the Mann–Whitney U test.

**Results:** Of 150 respondents (44 postgraduates, 106 CRRIs), 107 (71.3%) were aware of T-aPDT: 61.4% of postgraduates and 75.5% of CRRIs (p = 0.082). Among aware respondents, the median knowledge score was 13 of 15 (interquartile range 8–15), with no difference between groups (p = 0.261). Scores were polarised: 58.9% scored 12 or more, but 28.0% scored 8 or less. Knowledge was weakest for the cellular targets of reactive oxygen species (57.9% correct) and laser wavelength (68.2%). Most aware respondents (85.0%) agreed that T-aPDT reduces inflammation and promotes healing. In a sensitivity analysis excluding 40 responses completed in a group session, the median score fell to 10, and 39.0% scored 8 or less.

**Conclusion:** About seven in ten dental trainees were aware of T-aPDT, but knowledge was uneven, and a substantial minority understood little of its mechanism or parameters. Structured theoretical and hands-on training in light-based periodontal adjuncts is needed.

## Introduction

Periodontal disease refers to a group of conditions that affect the periodontium, including the gingiva, alveolar bone, cementum and periodontal ligament. Without intervention, gingivitis can progress to periodontitis, a chronic, destructive and irreversible condition characterised by loss of attachment, alveolar bone resorption and eventual tooth loss. Early detection and timely management are therefore essential ^[1]^.

Scaling and root planing (SRP) is the primary treatment for periodontitis. However, furcation involvement, deep pockets and the penetration of microorganisms into the tissues make it difficult to eliminate periodontal pathogens with SRP alone ^[2, 3]^. Photodynamic therapy (PDT) has therefore attracted attention as an adjunctive approach that may also reduce the pain and irritation associated with mechanical debridement.

PDT uses photosensitisers that, when activated by light of an appropriate wavelength, generate singlet oxygen and free radicals that are cytotoxic to target cells ^[3]^. Compared with other periodontal adjuncts, PDT can activate the photosensitiser through an optical fibre placed directly into the pocket, limiting damage to adjacent tissue, and it does not induce bacterial resistance ^[3, 4]^. Antimicrobial PDT (aPDT) is also useful in sites where root anatomy limits access for instrumentation and residual bacteria may persist ^[4]^.

Transgingival aPDT (T-aPDT) is a newer approach in which laser light is applied to the buccal and lingual surfaces of the gingiva rather than inserted into the pocket, making the procedure simpler and faster ^[5]^. Controlled clinical data on this transgingival approach are still limited ^[5]^.

Whether a new adjunctive therapy reaches patients depends partly on how familiar clinicians are with it. Surveys of dental practitioners and academicians in several countries have reported variable awareness of PDT and limited routine use ^[6–10]^, and a survey of periodontists in Chennai reported moderate awareness of lasers in periodontal therapy ^[11]^. Dental postgraduates and interns are the next generation of practitioners, and their awareness indicates how well current training prepares them for such adjuncts. To the authors’ knowledge, no study has assessed awareness of T-aPDT specifically among dental trainees in India.

This study therefore aimed to assess awareness and knowledge of T-aPDT among dental postgraduates and CRRIs in Chennai, and to compare these two groups.

## Materials and methods

### Study design and setting

This cross-sectional, questionnaire-based survey was conducted among dental postgraduates and CRRIs from dental institutions in Chennai, India, and is reported in accordance with the STROBE (Strengthening the Reporting of Observational Studies in Epidemiology) guidelines for cross-sectional studies.

### Participants and sample size

Dental postgraduates and interns enrolled in recognised institutions who were willing to participate were included, using convenience sampling. The required sample size was calculated using G*Power (version 3.1.9.7) for a chi-square test with an effect size (w) of 0.3, α = 0.05, power (1 − β) = 0.80 and 5 degrees of freedom, giving a minimum of 143 participants; the final sample of 150 exceeded this.

### Questionnaire

A structured, self-administered questionnaire was developed from published literature on PDT and related awareness surveys ^[3, 4, 6, 8]^. It had four sections: participant profile; awareness of T-aPDT and the source of that awareness; knowledge of its mechanism of action, indications, advantages and limitations (15 multiple-choice items); and perceptions of its clinical application (two items). Respondents who reported no awareness of T-aPDT did not complete the knowledge and perception sections. The correct answer to each knowledge item was predefined by the authors on the basis of the literature. The questionnaire was pretested for clarity and content validity with 10 postgraduate students, and the wording was revised before distribution.

### Data collection

Data were collected between 3 July and 2 October 2025 using a Google Forms questionnaire. The survey link was disseminated through institutional WhatsApp groups, email distribution lists, and social media platforms. Most participants completed the questionnaire individually.

Forty responses from SRM Dental College, Ramapuram, were received in two batches on the same evening. As these participants completed the questionnaire in a group setting without direct supervision, the independence of their responses could not be assured. Because the survey link was openly distributed, the number of individuals who received the invitation was unknown; therefore, a response rate could not be calculated.

Two duplicate submissions were identified through matching participant names and years of study. In each case, only the first submission was retained for analysis. After removal of duplicates, the final dataset comprised 150 responses. All retained questionnaires were complete, with no missing data.

### Statistical analysis

Responses were summarised as frequencies and percentages. Each correct knowledge answer scored 1 point, giving a total knowledge score of 0–15, which was summarised as mean ± standard deviation and median (interquartile range, IQR). Scores were also categorised as good (≥ 12, i.e. ≥ 80%), moderate (9–11, 60–79%) and poor (≤ 8, < 60%) [12], as is common in knowledge surveys.

Awareness was compared between postgraduates and CRRIs using Pearson’s chi-square test. Because several expected cell counts were small, the proportion answering each knowledge item correctly, and each perception item, was compared using Fisher’s exact test. Knowledge scores were compared using the Mann–Whitney U test. A p value < 0.05 was considered statistically significant; given the 15 item-level comparisons, a Bonferroni-adjusted threshold of 0.0033 is also reported. Because 40 responses were completed together without supervision, in which answers may not have been independent, a sensitivity analysis was repeated after excluding them. Analyses were performed in Python 3.13 using the SciPy library (version 1.18).

### Ethical considerations

The study was approved by the Institutional Review Board of SRM Dental College, Ramapuram, Chennai, India, and was conducted in accordance with the Declaration of Helsinki as revised in 2024. The first page of the online form explained the purpose of the study, and participants gave informed consent before answering. Participation was voluntary. Names were collected only to identify duplicate submissions and were removed before analysis.

## Results

### Participants and awareness

Of the 150 respondents, 44 (29.3%) were postgraduates (15 first-year, 13 second-year and 16 third-year) and 106 (70.7%) were CRRIs (Fig. 1). Overall, 107 (71.3%) reported awareness of T-aPDT: 27 of 44 postgraduates (61.4%) and 80 of 106 CRRIs (75.5%) (Fig. 2). The difference was not statistically significant (χ^2^ = 3.03, df = 1, p = 0.082).

**Fig. 1.**
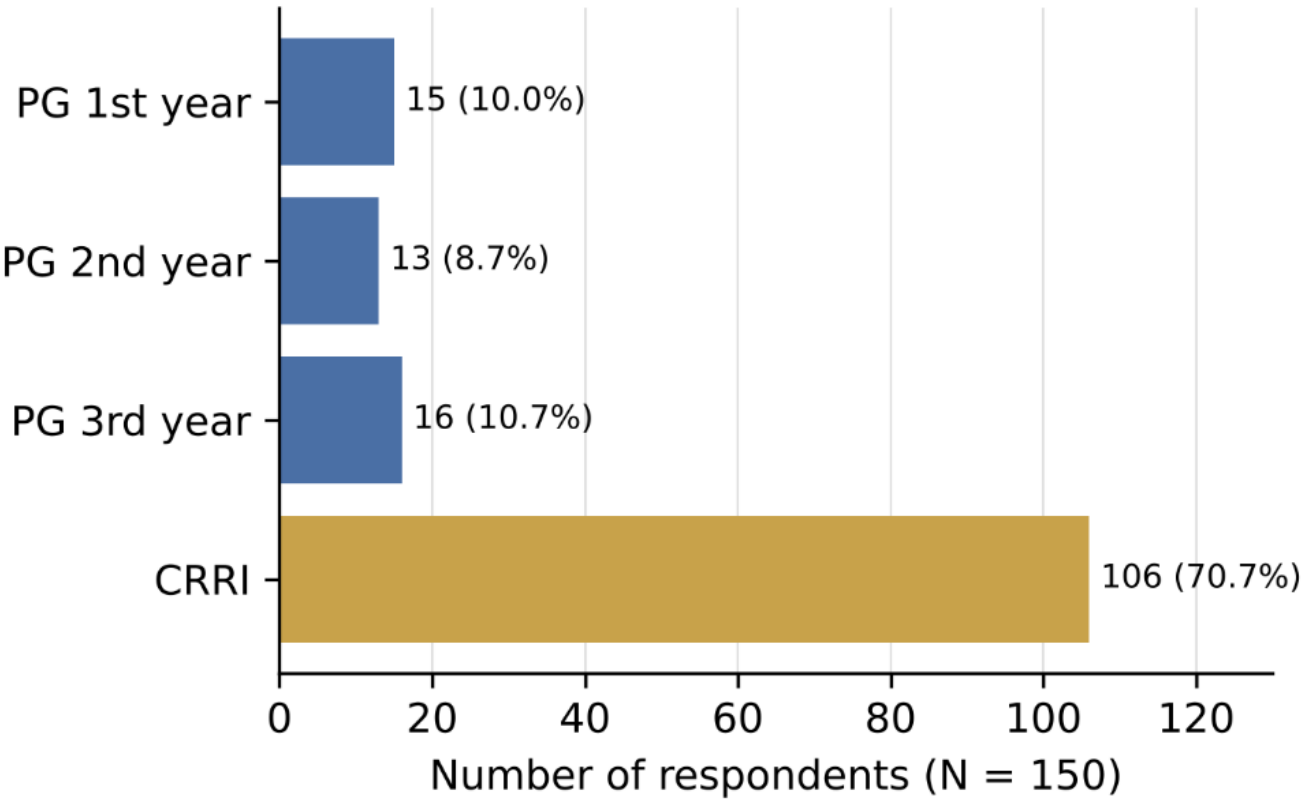
Distribution of respondents by academic level (N = 150). PG, postgraduate; CRRI, Compulsory Rotatory Residential Intern

**Fig. 2.**
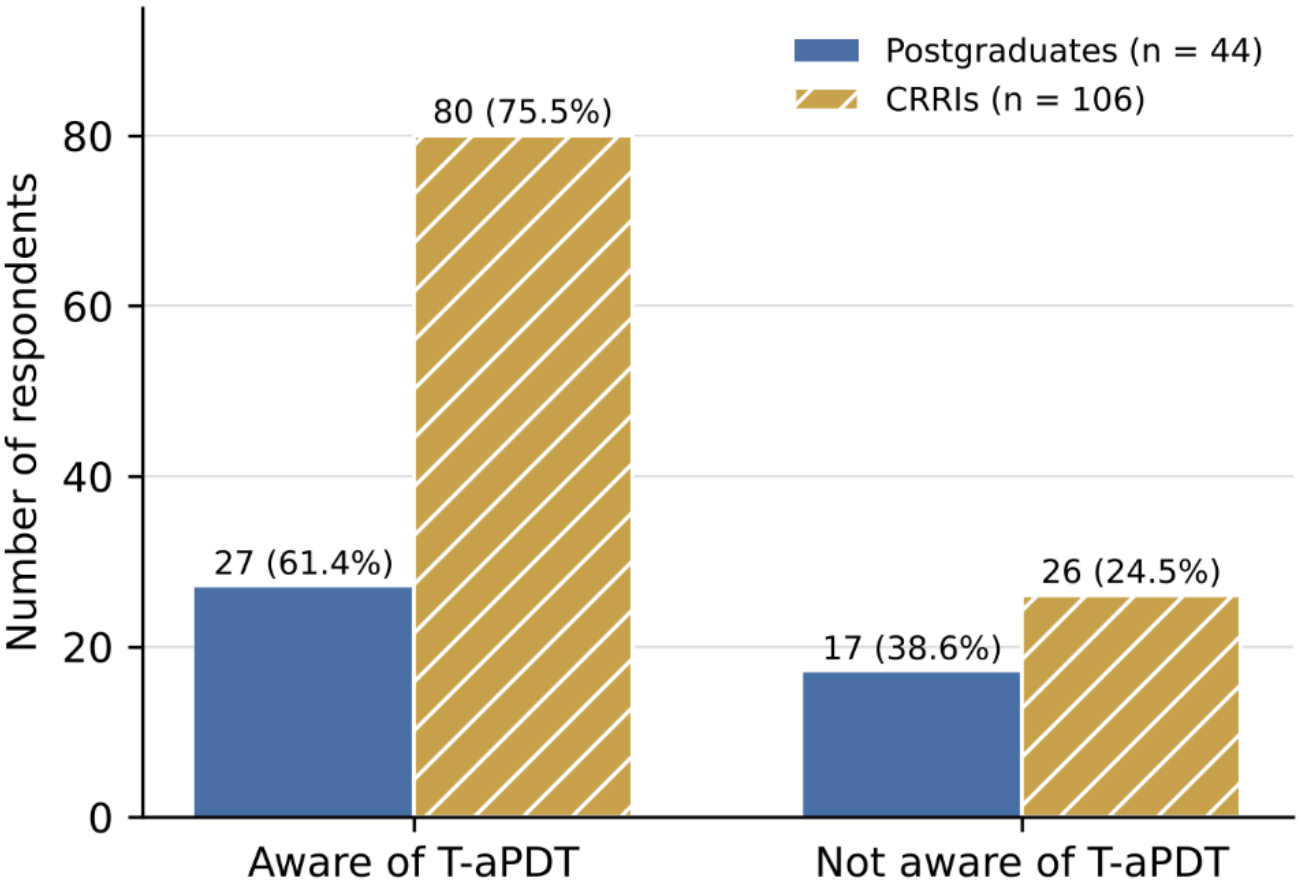
Awareness of transgingival antimicrobial photodynamic therapy (T-aPDT) among postgraduates (n = 44) and Compulsory Rotatory Residential Interns (CRRIs) (n = 106). Values are numbers of respondents with percentages of each group

Among the 107 aware respondents, the most common sources of information were journal articles (36.4%), conferences (24.3%) and online platforms (22.4%), followed by fellow students (8.4%) and other sources (8.4%) (Fig. 3).

**Fig. 3.**
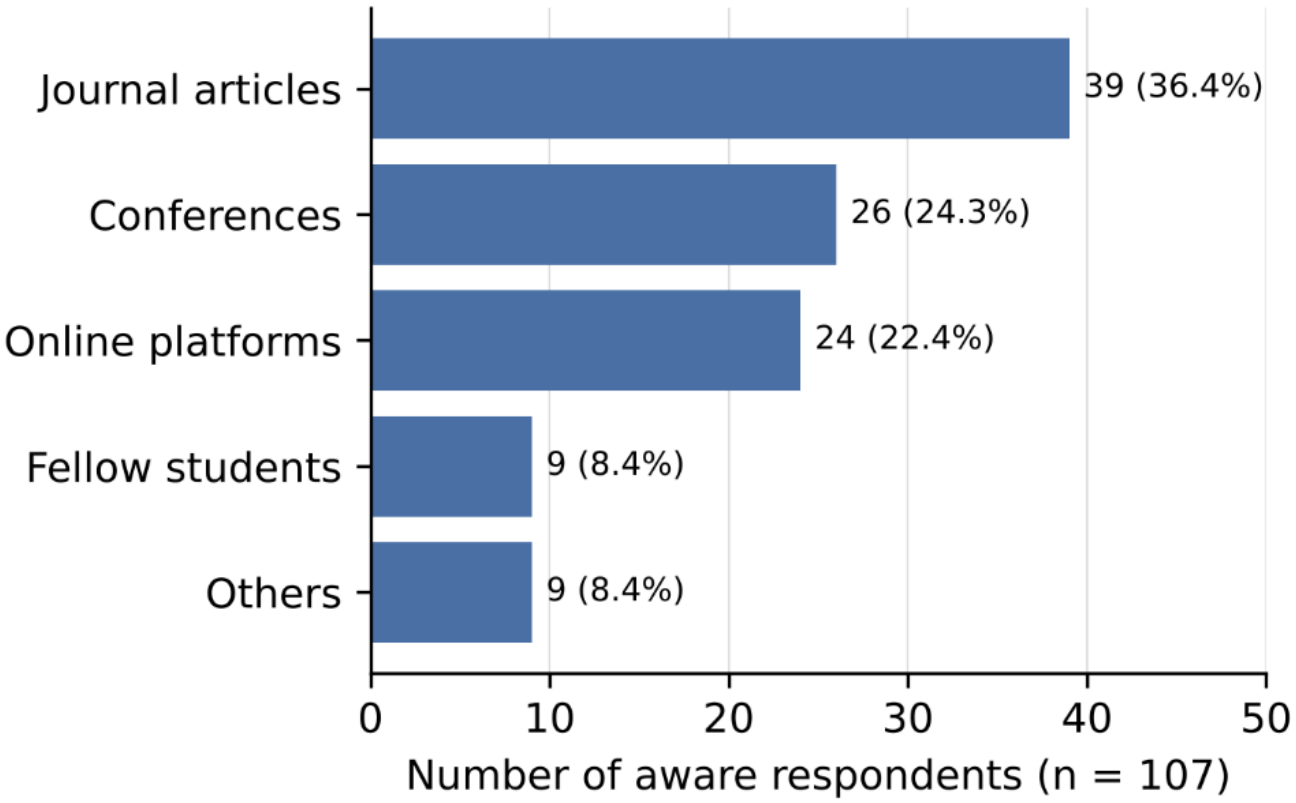
Sources of information about transgingival antimicrobial photodynamic therapy among respondents aware of the technique (n = 107)

### Knowledge of T-aPDT

Responses to the knowledge items are shown in Table 1. The proportion answering correctly ranged from 57.9% to 82.2% across items. Knowledge was highest for the gingiva as the tissue through which light is transmitted (82.2%), anaerobic bacteria as the primary microbial target (82.2%) and production of reactive oxygen species (ROS) as the primary mechanism of action (79.4%). It was lowest for recognising that ROS damage the cell membrane, proteins and DNA together (57.9%), the wavelength range of the lasers used (68.2%), the combined advantages of the technique (69.2%) and the typical light exposure time (70.1%).

**Table 1.**
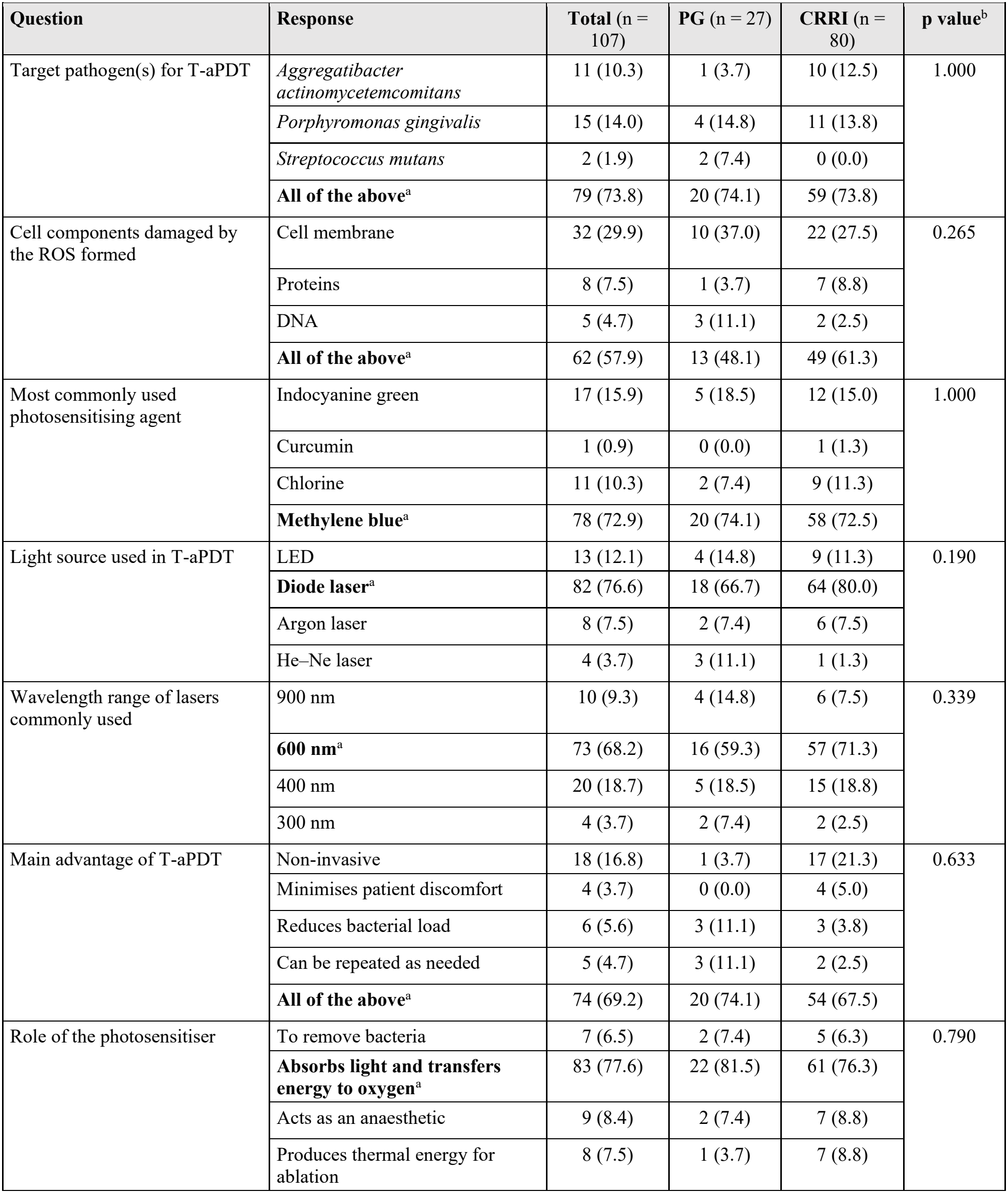
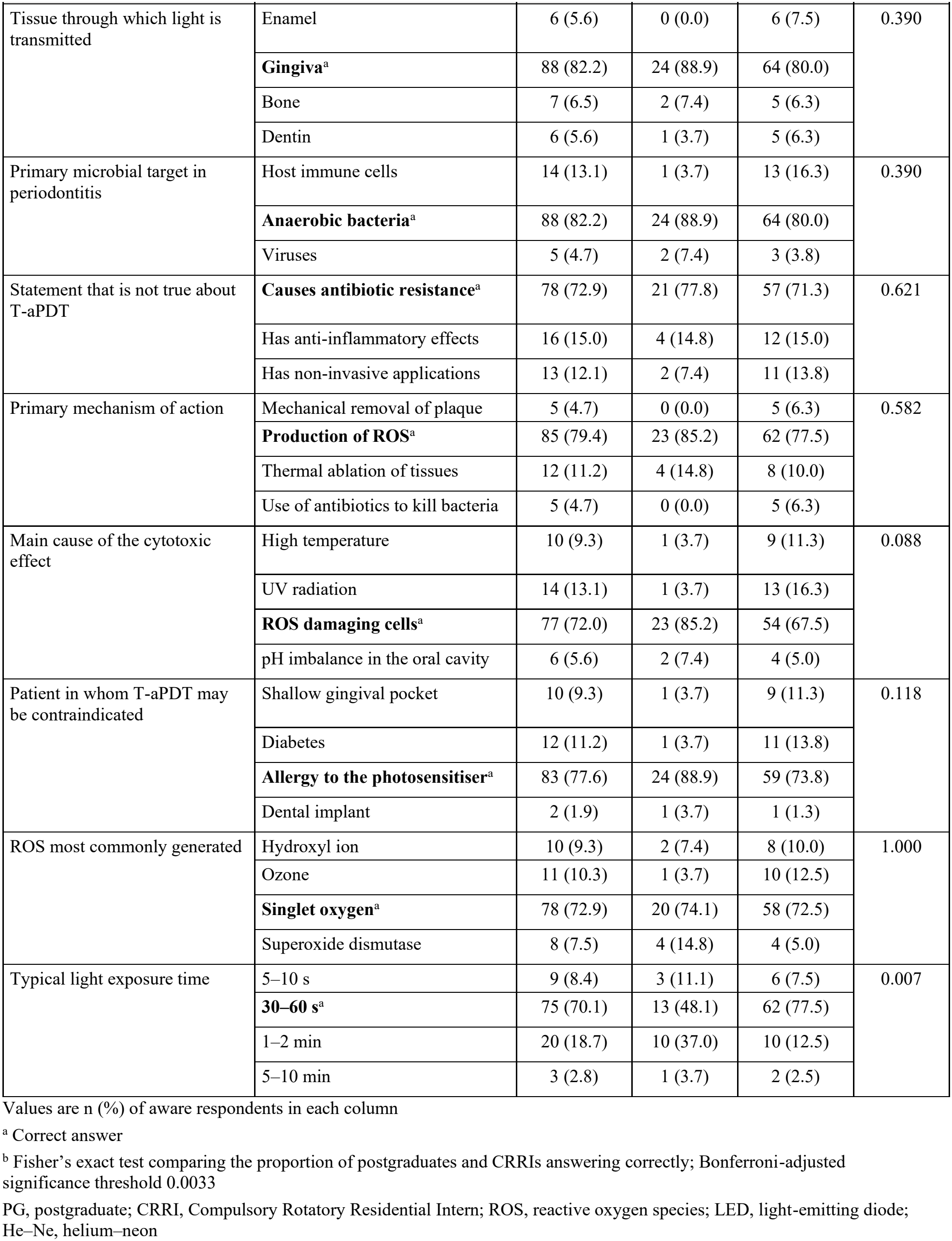
Knowledge of transgingival antimicrobial photodynamic therapy (T-aPDT) among respondents aware of the technique, overall and by group.

The mean knowledge score was 11.1 ± 4.1 out of 15 (median 13, IQR 8–15). Scores were polarised: 63 respondents (58.9%) had good knowledge, 14 (13.1%) moderate knowledge and 30 (28.0%) poor knowledge. Scores did not differ between postgraduates (median 12, IQR 10–13) and CRRIs (median 13, IQR 7–15; p = 0.261).

At item level, only one comparison reached p < 0.05: fewer postgraduates than CRRIs identified the typical exposure time (48.1% vs 77.5%, p = 0.007). This difference did not meet the Bonferroni-adjusted threshold. No other item differed between groups (all p ≥ 0.088).

### Perceptions of clinical use

Most aware respondents strongly agreed (31.8%) or agreed (53.3%) that T-aPDT reduces inflammation and promotes wound healing, while 4.7% disagreed (Table 2). Nearly nine in ten (89.7%) considered that T-aPDT could be used to manage gingivitis in patients undergoing orthodontic treatment. Neither perception differed between groups.

**Table 2.** Perceptions of the clinical application of transgingival antimicrobial photodynamic therapy (T-aPDT) among respondents aware of the technique, overall and by group.

| **Question** | **Response** | **Total** (n = 107) | **PG** (n = 27) | **CRRI** (n = 80) | **p value**<sup>b</sup> |
|---|---|---|---|---|---|
| T-aPDT reduces inflammation and promotes wound healing | Strongly agree | 34 (31.8) | 11 (40.7) | 23 (28.7) | 0.226 |
|  | Agree | 57 (53.3) | 10 (37.0) | 47 (58.8) |  |
|  | Neutral | 11 (10.3) | 5 (18.5) | 6 (7.5) |  |
|  | Disagree | 5 (4.7) | 1 (3.7) | 4 (5.0) |  |
| T-aPDT could be used to manage gingivitis in patients undergoing orthodontic treatment | Yes | 96 (89.7) | 24 (88.9) | 72 (90.0) | 1.000 |
|  | No | 11 (10.3) | 3 (11.1) | 8 (10.0) |  |

Values are n (%) of aware respondents in each column
<sup>b</sup> Fisher’s exact test comparing postgraduates and CRRIs (agree or strongly agree vs other responses; yes vs no)
PG, postgraduate; CRRI, Compulsory Rotatory Residential Intern

### Sensitivity analysis

The 30 aware respondents from the group session scored markedly higher than other respondents (mean 14.0 ± 1.1; 12 scored 15 out of 15). After excluding all 40 group-session responses (n = 110), awareness was 70.0% (67.7% of postgraduates and 70.9% of CRRIs; p = 0.746). Among the remaining 77 aware respondents, the median knowledge score was 10 (IQR 7–14); 44.2% had good knowledge and 39.0% poor knowledge. Scores still did not differ between groups (p = 0.609), and the difference in exposure-time knowledge was no longer significant (52.4% vs 71.4%, p = 0.175).

## Discussion

In this survey of dental trainees in Chennai, 71.3% of respondents were aware of T-aPDT. Awareness was somewhat higher among CRRIs than postgraduates, but the difference was not statistically significant and almost disappeared when group-session responses were excluded, so awareness did not appear to depend on level of training. Knowledge among aware respondents was uneven rather than uniformly moderate: more than half scored well, but over a quarter answered fewer than 60% of items correctly, a proportion that rose to almost four in ten when group-session responses were excluded. Understanding was weakest for the cellular targets of ROS and for treatment parameters such as wavelength and exposure time, which are the details a clinician needs to apply the technique correctly.

The high, tightly clustered scores of respondents who completed the survey together suggest that answers may have been discussed during that session. The sensitivity analysis, which excludes these responses, therefore probably gives a more realistic estimate of individual knowledge, and indicates that the overall results may overstate it.

Previous surveys have reported broadly comparable awareness of PDT. In Riyadh, dental academicians showed average knowledge of PDT, and more than 85% wanted lectures or workshops on it ^[8]^, and a multinational survey found an acceptable level of basic awareness among dental practitioners ^[6]^. Other surveys of dental practitioners have also assessed knowledge of and attitudes towards PDT in clinical practice ^[7, 9]^. These studies, however, assessed PDT in general, whereas the present study asked specifically about the transgingival technique, so the comparisons are approximate.

In Saudi Arabia, most restorative dentists showed moderate knowledge of aPDT, and many regarded it as an effective adjunctive therapy ^[7]^. Microorganisms involved in restorative applications, including *Streptococcus mutans, Actinomyces* and *Lactobacillus* species, are susceptible to photodynamic oxidative damage in the same way as periodontal pathogens, which supports the use of aPDT across dental specialties ^[4]^.

Awareness does not necessarily lead to use. A survey of 120 dentists in Varna, Bulgaria, assessed awareness, clinical use of and interest in aPDT, and concluded that focused efforts such as lectures were needed to promote its use in daily practice ^[10]^. The present study did not assess barriers to use, but the gap it found between general awareness and detailed knowledge is consistent with limited practical exposure. A previous survey in Chennai likewise reported moderate awareness of lasers among periodontal practitioners ^[11]^.

Systematic reviews and clinical trials indicate that aPDT used as an adjunct to mechanical periodontal therapy can improve clinical and microbiological outcomes ^[13–15]^. For the transgingival technique specifically, however, controlled clinical evidence remains limited ^[5]^. Training should therefore cover both how T-aPDT works and how far the current evidence supports its use.

The lower proportion of postgraduates who identified the exposure time was not robust: it did not survive correction for multiple comparisons or exclusion of group-session responses, and should be regarded as exploratory. We did not analyse postgraduates by specialty, which may also have influenced their responses.

Structured theoretical modules, simulation-based learning and continuing dental education may help improve familiarity with T-aPDT and confidence in using it ^[16]^.

## Limitations

This study has several limitations. Convenience sampling and online distribution may have introduced selection bias, since trainees interested in lasers may have been more likely to respond, and the response rate could not be calculated because the link was shared openly. About a quarter of responses were completed together without supervision, where answers may have been shared; this was addressed with a sensitivity analysis, but it may have inflated the overall knowledge estimates. Awareness was self-reported, and knowledge was assessed only among respondents who reported awareness, so the knowledge results apply to that subgroup. The questionnaire was pretested for clarity and content validity but its reliability was not formally assessed. The postgraduate group was small and was not analysed by specialty, which limited the power of group comparisons. Finally, the study was confined to one city, so the findings may not apply to trainees elsewhere; multicentre studies are needed to confirm them.

## Conclusion

About seven in ten dental trainees in Chennai were aware of T-aPDT, with no significant difference between postgraduates and interns. Knowledge among those aware was uneven: many scored well, but a substantial minority understood little of the technique’s mechanism or treatment parameters, and individual knowledge is likely lower than the overall figures suggest. Given the emerging evidence for aPDT as a periodontal adjunct, structured theoretical instruction and hands-on training in the dental curriculum may help bridge the gap between awareness and clinical use.

## Data Availability

All data produced in the present study are available upon reasonable request to the authors.

## Declarations

### Ethics approval

The Institutional Review Board of SRM Dental College, Ramapuram, Chennai, India, approved this study, which was conducted in line with the principles of the Declaration of Helsinki.

### Consent to participate

Informed consent was obtained from all individual participants included in the study.

### Data availability

The datasets generated and analysed during the current study are available from the corresponding author on reasonable request.

### Author contributions

Conceptualization: Neena S, C.M. Anitha; Methodology: Neena S, Jovita A; Investigation: Neena S, Jovita A, Kaushik K, Green Damian A L; Formal analysis: Neena S, C.M. Anitha, Kaushik K, Green Damian A L; Writing – original draft: Neena S, C.M. Anitha, Kaushik K, Green Damian A L; Writing – review and editing: C.M. Anitha, Neena S, Jovita A; Supervision and validation: C.M. Anitha. All authors read and approved the final manuscript.

## Acknowledgements

The authors thank the participating postgraduates and interns.

